# Survey: Caregiver Perspectives on Readiness for Gene Therapy in Okur-Chung Neurodevelopmental Syndrome, a *CSNK2A1*-Related Neurodevelopmental Disorder

**DOI:** 10.64898/2026.12.28.26371515

**Authors:** Caroline Bodnya, Elizabeth Chaffin, Jennifer Sills, Brandon M. Henry, Gabrielle V. Rushing

**Affiliations:** CSNK2A1 Foundation, Burlingame, CA, USA; Aurelix Bio, San Antonio, TX, USA

**Keywords:** CSNK2A1, OCNDS, gene therapy, caregiver perspectives, rare disease, survey

## Abstract

**Background:** Gene-based therapies are increasingly under development for rare neurodevelopmental disorders (NDDs). However, limited data exist on caregiver perspectives regarding acceptability, concerns, and information needs that may influence trial participation and consent. Understanding these factors is particularly important for ultra-rare conditions, where trial feasibility and patient-centered design are critical. Okur-Chung Neurodevelopmental Syndrome (OCNDS), a *CSNK2A1*-related NDD, provides a relevant case example for evaluating caregiver perspectives on future gene-based therapies.

**Objectives:** To characterize OCNDS caregiver perspectives regarding gene-based therapies.

**Design:** Cross-sectional, caregiver-reported survey.

**Methods:** We conducted a caregiver-reported survey in the OCNDS community assessing openness to gene-based therapies, delivery methods, perceived concerns and risks, and priority information needs. Multiple-selection responses were separated into individual items and summarized by frequency and percentage. The survey was distributed by email and social media from December 19, 2025, to January 26, 2026.

**Results:** Fifty-one caregivers completed the survey. Caregivers demonstrated openness to gene-based therapies: 53% were willing to consider them, while 43% were unsure and needed more information. Notably, 71% would still consider or maybe consider a therapy that halted disease progression without reversing existing symptoms. Acceptability was strongly influenced by how invasive the delivery method was, with intravenous delivery most frequently acceptable (71%). Delivery-related concerns centered on safety (88%), long-term risks (84%), and pain or stress for the child (80%); the most common concerns specific to gene therapy were safety (82%), the need for more research (65%), irreversibility (49%), inability to receive subsequent therapies (39%), and uncertainty regarding age-dependent outcomes (35%). Families wanted to know more about safety (86%), expected benefits (82%), differences between treatments (63%), and how clinical trials work (59%).

**Conclusions:** Caregivers of individuals with OCNDS demonstrated openness to gene-based therapies, with decision-making driven primarily by safety, uncertainty, and concern for the child’s burden. Acceptance of therapies that halt progression without reversing symptoms has direct relevance for endpoint strategy in early-phase trials. These findings underscore the importance of transparent, family-centered communication, and trial designs that explicitly address safety, reversibility, and procedural support. Together, they suggest a framework for incorporating caregiver perspectives into trial readiness assessments and consent processes in ultra-rare NDDs.

**Plain Language Summary:** We administered a survey to caregivers of individuals with Okur-Chung Neurodevelopmental Syndrome (OCNDS) to assess their perspectives on gene-based treatments for their children. OCNDS is an ultra-rare genetic condition caused by changes in the *CSNK2A1* gene. OCNDS affects development, movement, cognition, sleep, and communication. Researchers are exploring whether novel gene-based therapies could be applied to OCNDS to address the underlying genetic change in OCNDS rather than simply addressing individual symptoms with multiple medications or therapies.

Before gene-based therapies are tested in humans, many experiments need to take place to ensure something is safe and that it works. To determine whether this type of therapeutic approach is something the patient advocacy organization for OCNDS should focus efforts on, the organization asked caregivers of individuals with OCNDS to complete a survey to learn about their views on gene-based therapies. We received 51 caregiver responses, and most caregivers were open to the concept, with only 4% of respondents opposed; ∼53% would consider it for their child and ∼43% were unsure rather than opposed. Additionally, many caregivers expressed that they would still consider (41%) or maybe consider (29%) a gene-based treatment that halted progression of symptoms instead of curing existing symptoms.

Caregiver perspectives on treatment delivery varied with most selecting treatment through a vein (an IV) as an acceptable approach vs. other more invasive procedures (e.g., brain surgery). The biggest concerns selected centered around safety including possible side effects and long-term risks to the child. Additional concerns were that gene-based therapies cannot be reversed once provided, and that receiving a treatment could prevent other treatment options in the future. In summary, OCNDS caregivers are open to gene-based therapies with concerns centered around safety and concern for the burden on their child.

## INTRODUCTION

Okur-Chung Neurodevelopmental Syndrome (OCNDS), also referred to as *CSNK2A1*-related neurodevelopmental disorder (*CSNK2A1-*NDD), is an ultra-rare genetic condition caused by pathogenic variants in the *CSNK2A1* gene.^1^ OCNDS is characterized by developmental delay, hypotonia, speech and language impairment, behavioral challenges, sleep issues, and variable medical complexity.^2,3^ Clinical features emerge early in life, with delayed motor milestones, hypotonia, and feeding difficulties evident in infancy, followed by persistent delays in speech and language development.^1–5^ Reported developmental milestones are typically delayed, with independent sitting, walking, and first meaningful words occurring later than expected in many individuals.^3^ Although developmental delays are often significant, OCNDS is generally not described as a neurodegenerative condition, and individuals may continue to make developmental gains over time.^2^ Some features may also become more apparent with age; for example, recent phenotypic analyses suggest that microcephaly may be under-recognized in OCNDS and, in some individuals, may be subtle or absent at birth but emerge later in development.^6,7^ Behavioral features, sleep disturbances, seizures, educational needs, and communication-related challenges may also shape clinical care and family priorities across childhood and adolescence.^2,6,8,9^ Adult reports are sparse but include later-recognized neurologic concerns, such as recurrent generalized tonic-clonic seizures beginning at age 29 followed by cognitive and language changes in one report,^10^ and worsening balance, coordination difficulties, and ataxia in the early fourth decade in another.^6^ However, adult data in OCNDS remain limited, and later-emerging neurologic features have not been systematically characterized.^8^ A single report of an individual living into their late 60s suggests that OCNDS does not necessarily preclude longevity,^11^ although lifespan data remain limited. Furthermore, documented familial cases demonstrate that OCNDS can be transmitted in an autosomal dominant pattern, indicating that fertility may be preserved in at least some affected adults.^11,12^ Existing evidence highlights that the clinical trajectory is variable and may be affected by both variant type and location. For example, in one analysis, individuals with null variants in *CSNK2A1* were reported to have lower frequencies of language deficits, dysmorphic facial features, and intellectual disability than individuals with missense variants, suggesting that null variants may be associated with an overall milder phenotype.^6^ A separate analysis suggests that individuals with variants in conserved loop regions of CK2α may experience greater symptom burden.^3^ Taken together, the available literature suggests that OCNDS is an early-onset neurodevelopmental condition with substantial developmental, medical, and genotypic heterogeneity, evolving age-related care priorities, and limited systematically collected adult data. These features are directly relevant to gene therapy readiness, as families may weigh potential benefits, risks, meaningful outcomes, and timing of intervention differently depending on age, symptom burden, genotype, and expectations for future functioning. As advances in gene-based therapeutic platforms accelerate, there is growing interest in their potential application to rare neurodevelopmental disorders (NDDs), such as OCNDS.

The therapeutic landscape for rare NDDs is shifting from symptomatic management toward disease-modifying genetic interventions. Antisense oligonucleotides (ASOs) have established a regulatory and clinical precedent for nucleic acid–based intervention in pediatric neurological disease, beginning with nusinersen, the first FDA-approved treatment for spinal muscular atrophy, and extending to individualized, mutation-specific ASOs, such as milasen, designed and administered to a single child with CLN7 Batten disease within approximately one year of first contact with the patient.^13,14^ In parallel, adeno-associated virus (AAV)–mediated gene transfer has advanced from precedent to approval for monogenic neurological disease, exemplified by eladocagene exuparvovec, the first FDA-approved gene therapy delivered directly to the brain, for aromatic L-amino acid decarboxylase deficiency.^15^ OCNDS, as a single-gene disorder caused by *CSNK2A1* variants, is mechanistically plausible for such approaches, positioning gene-based therapy as a realistic rather than a hypothetical prospect for this community and making empirical characterization of caregiver readiness timely. While preclinical and translational efforts often focus on biological feasibility, successful clinical development in rare diseases depends heavily on caregiver engagement, trial acceptability, and ethically robust consent processes. Families of individuals with NDDs frequently balance perceived therapeutic promise against concerns related to safety, procedural burden, and uncertainty, particularly when therapies may be irreversible or administered at young ages.^16^

Despite this momentum, empirical data on caregiver perspectives toward gene-based therapies in ultra-rare NDDs remain sparse. Survey-based studies in other rare disease communities, including Friedreich ataxia, Rett syndrome, Fragile X syndrome, and Gaucher disease, have begun to characterize patient and caregiver attitudes, hopes, and concerns regarding emerging genetic therapies.^16–20^ These efforts share a consistent conclusion: caregiver priorities meaningfully inform trial design, endpoint selection, and communication strategy. Building on this work, there remains a need to examine how caregiver perspectives in ultra-rare NDDs may inform early-phase trial design and regulatory planning, particularly when affected individuals are young, medically complex, or unable to self-report. OCNDS presents a distinct context: mostly children, and many, including affected adults with intellectual disability, rely on caregivers or legal guardians as the practical and legal decision-makers for trial enrollment and consent. In this setting, caregiver perspectives are not a proxy for patient views but the actual center of participation decisions, making their characterization directly relevant to trial feasibility.

To date, no formal trial-readiness data have been reported for the OCNDS population. The objective of this study was to quantitatively characterize caregiver perspectives within the OCNDS community regarding gene-based therapies, including overall willingness, acceptability of delivery methods, the concerns shaping caregiver decision-making, perceptions of specific therapeutic modalities, and priority information needs. By characterizing these factors, we aim to inform patient-centered trial readiness and provide a model for caregiver-informed therapeutic development applicable to other ultra-rare NDDs.

## METHODS

### Study design

This cross-sectional survey was administered to caregivers of individuals diagnosed with OCNDS. Participants were recruited through community outreach channels associated with the CSNK2A1 Foundation, a patient advocacy organization dedicated to OCNDS. Participation was voluntary and representativeness could not be formally assessed, as demographic and clinical data on non-responding families were not available; the study population may therefore not capture the full range of characteristics and perspectives within the OCNDS community. Medical complexity was caregiver-reported using broad categorical descriptors (mild, moderate, significant, severe); no formal clinical definitions were provided for these categories. No sample size calculations were used. The Consensus-Based Checklist for Reporting of Survey Studies (CROSS) was used to guide reporting of this study^21^.

### Data collection methods

Caregivers were recruited using a convenience sampling strategy through the CSNK2A1 Foundation email list and social media channels. Eligible participants were caregivers of individuals with a reported diagnosis of OCNDS, and the survey was open for responses from December 19, 2025, through January 26, 2026. Participation was voluntary, and informed consent was obtained through completion and submission of the online survey. Since the survey link was shared through both direct and publicly accessible communication channels, the total number of families reached is unknown. Caregivers who completed the survey within the first two weeks of distribution were eligible for entry into a raffle for a $100 Amazon gift card. Raffle entry was optional, unrelated to survey responses, and did not require participation beyond survey completion. Respondents who wished to enter the raffle were asked to provide an email address. Submission of an email address was not required to complete the survey.

A total of 70 survey responses were initially received. After concerns arose that the publicly shared survey link could have been accessed by individuals outside the intended study population, Foundation staff conducted an eligibility review. For respondents who voluntarily provided an email address, the address was cross-referenced with available Foundation records, including family registration and mailing-list records. Responses were excluded when the respondent’s connection to the OCNDS community could not be verified or when submission patterns raised concerns about potential duplicate or ineligible participation. This review identified 19 responses for exclusion, including a cluster of seven responses sharing the same surname but using different email addresses that appeared potentially linked. Investigators analyzed only the resulting de-identified dataset.

The final analytic sample included 51 caregivers of individuals with OCNDS, reflecting approximately 13% of families registered with the Foundation at the time of survey completion. Because participation was voluntary, the study population may not capture the full range of characteristics and perspectives represented within the OCNDS community. The present study constitutes a secondary analysis of pre-existing, de-identified survey data. No new participant recruitment, interaction, or data collection was conducted for this analysis. This secondary analysis was reviewed by Salus IRB and determined to be exempt from the need for IRB review under 45 CFR 46.104(d)(4) (Common Rule Category 4; Salus Number 26361). All results were analyzed and reported in aggregate, de-identified form.

The survey was not pre-tested and was administered through Google Forms. The survey included multiple sections assessing caregiver-reported demographics, baseline familiarity with and openness to gene-based therapies, acceptability of potential delivery methods, general and gene therapy-specific concerns influencing decision-making, trial participation considerations, and priority topics for further education **(Supplementary Table 1)**. Of note, survey items used the term “gene-based treatments” to support accessibility for respondents. In the manuscript, “gene-based treatments” and “gene-based therapies” are used interchangeably. The survey included nineteen questions: 11 single-choice, 6 multiple-selection, and 2 optional open-text questions. Multiple-selection questions included “choose all that apply” items designed to capture the range of factors that may shape caregiver decision-making. For the question about delivery method concerns, respondents were asked to select their top three concerns. However, this limit was not enforced by the survey platform and some respondents selected more than three. All selections were retained in the analysis. The survey was administered in English, with translated versions available as reference materials to support non-English-speaking respondents.

### Data analysis

Responses were summarized descriptively. For multiple-selection questions, response combinations were decomposed into individual items and counts, and percentages were calculated based on the total number of respondents. Percentages therefore exceed 100% where applicable. Data were analyzed using spreadsheet-based pivot tables and summary statistics. Medical complexity was self-reported by caregivers using four categories (mild, moderate, significant, severe); because sample sizes were small within some categories, stratified results by medical complexity are presented descriptively as within-category proportions. Exploratory data visualization and figure development were supported using Base44^22^, an interactive analytics platform that enabled rapid generation and comparison of multiple graphical formats. A large language model–assisted tool (ChatGPT) was used to support refinement of language, grammar, color choices for figures, and overall flow of the manuscript. These tools did not contribute to study design, data analysis, or interpretation of results. Data visualization and figure preparation were performed using GraphPad Prism, v11.0.2 (GraphPad Software, Boston, MA, USA). Final figure layout and graphical editing were completed using Affinity Designer 2, v2.6.5 (Serif Europe Ltd., Nottingham, UK). All content was reviewed and approved by the authors.

## RESULTS

### Participant characteristics

A total of 51 caregivers of individuals with OCNDS completed the survey. Caregiver-reported child age spanned multiple developmental stages, with the largest proportion of children aged 7–12 years (29.4%, 15/51), followed by 3–6 years (23.5%, 12/51), 13–17 years (21.6%, 11/51), 18 years or older (17.6%, 9/51), and under 3 years (7.8%, 4/51) **(Figure 1A)**. Caregiver-reported medical complexity was most frequently described as moderate (41.2%, 21/51), followed by significant (35.3%, 18/51), mild (15.7%, 8/51), and severe (7.8%, 4/51) **(Figure 1B)**. Across age groups, moderate and significant medical complexity predominated **(Figure 1C)**. Higher levels of reported complexity (significant and severe) were most frequently reported by caregivers with children aged 7–12 years **(Figure 1C)**. Severe complexity was uncommon across all age groups.

**Figure 1.**
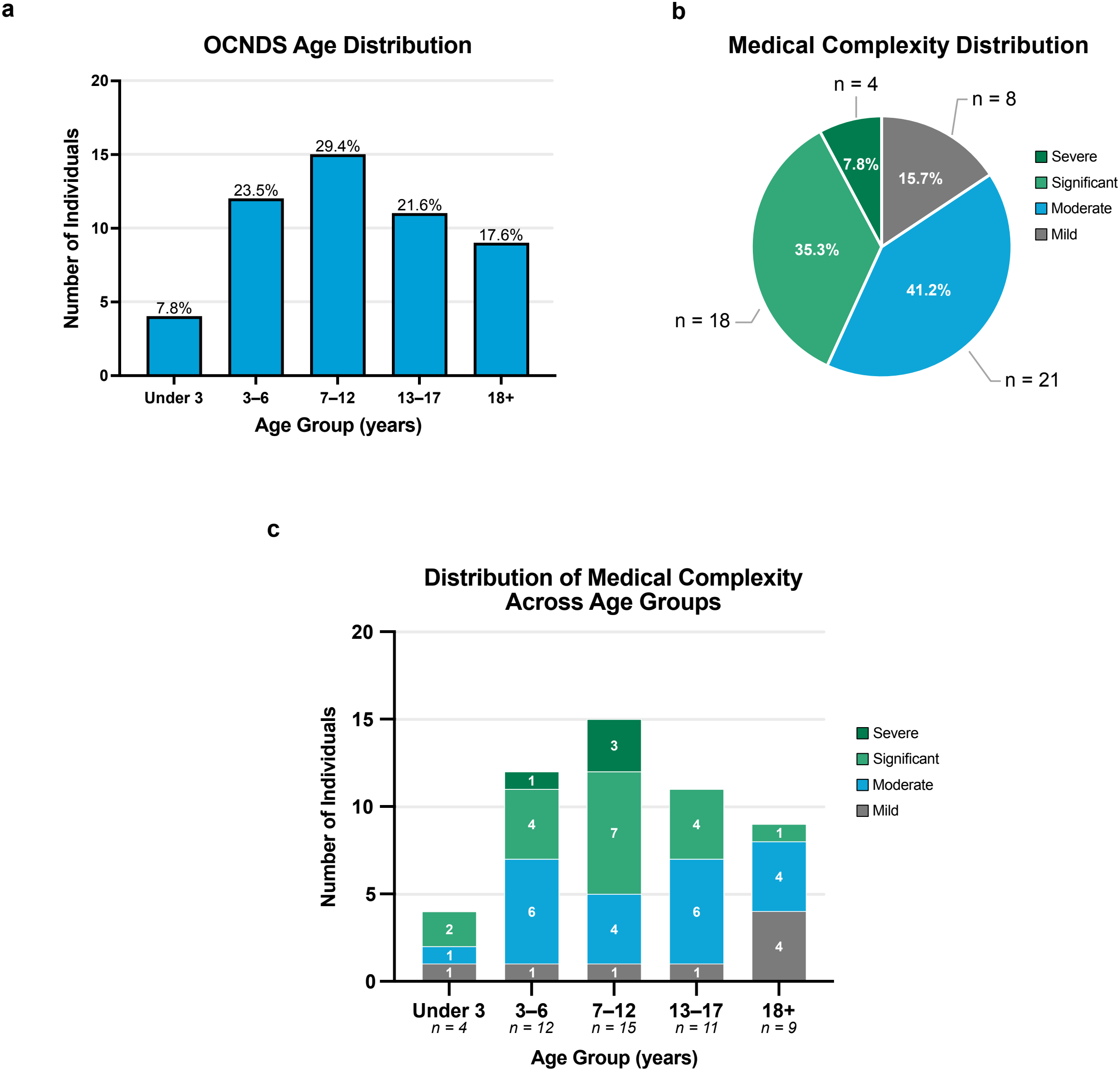
Age distribution and medical complexity of individuals with OCNDS. Demographic and clinical characteristics of individuals with OCNDS, as reported by caregivers (n = 51). Bar heights represent the number of individuals within each category, and percentages indicate the proportion of the overall cohort within each age or medical complexity category. a) Summary of age ranges of affected individuals represented by this survey. b) Caregiver-reported medical complexity (mild, moderate, significant, or severe). c) Caregiver-reported medical complexity separated by age groups. Stacked bars show the number of individuals in each medical complexity category within each age group. Total age group sample sizes are shown below the age labels. Category counts (mild, moderate, significant, severe) by age group are displayed on their respective portion of the bar.

### Familiarity with gene-based therapies

Nearly half of caregivers (43.1%, 22/51) reported at least some familiarity with gene-based therapies, including 3.9% (2/51) who indicated they were very familiar and 39.2% (20/51) who indicated they were somewhat familiar **(Figure 2A)**. An additional 41.2% (21/51) of caregivers reported that they had previously heard of gene-based therapies. Caregivers of older children generally reported greater familiarity with gene-based treatments, with the highest levels of familiarity observed among caregivers of individuals aged 13–17 years and 18 years or older **(Figure 2B).** In contrast, familiarity with gene-based treatments did not show a clear pattern across caregiver-reported medical complexity **(Figure 2C)**.

**Figure 2.**
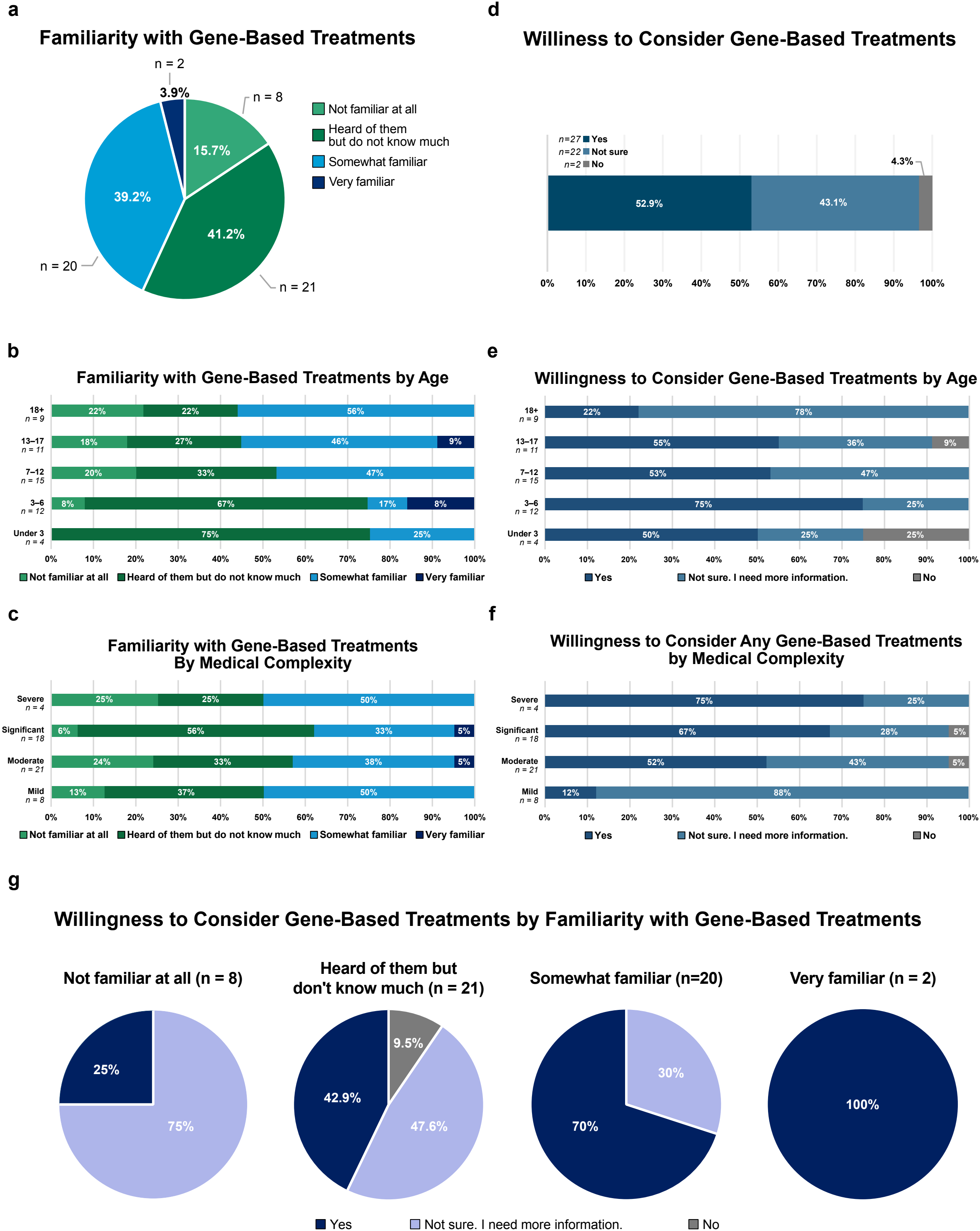
Familiarity and willingness to consider gene-based therapies. a) Familiarity with gene-based treatments. b) Familiarity with gene-based treatments by age group. c) Familiarity with gene-based treatments by caregiver-reported medical complexity. d) Willingness to consider gene-based treatments. e) Willingness to consider gene-based treatments by age group. f) Willingness to consider gene-based treatments by medical complexity. g) Willingness to consider gene-based treatments by familiarity with gene-based therapies. Percentages represent the proportion of respondents within each subgroup. Decimals were rounded.

### Willingness to consider gene-based therapies

Overall, caregivers demonstrated openness to considering gene-based therapies. Over half (52.9%, 27/51) were willing to consider gene-based therapy, 43.1% (22/51) were unsure and needed more information, and only 3.9% (2/51) were not willing **(Figure 2D)**. Responses varied somewhat by the age of the individual with OCNDS: willingness to consider gene-based therapies was highest among caregivers of children aged 3–6 years (75%, 9/12), whereas the need for more information was most common among caregivers of individuals aged 18 years or older (78%, 7/9) **(Figure 2E)**. Willingness to consider gene-based treatments also differed with caregiver-reported medical complexity **(Figure 2F)**. Generally, higher willingness was associated with higher reported medical complexity (moderate, significant, or severe): willingness 52–75% vs. 12% in mild complexity. Caregivers of children with mild medical complexity also most frequently reported needing further information in order to consider gene-based therapies.

Caregivers who were more familiar with gene therapy reported higher willingness to consider it for their child. Willingness increased stepwise with familiarity, rising from 25% (2/8) among caregivers who were unfamiliar with gene therapy to 43% (9/21) among those who had heard of it, 70% (14/20) among those somewhat familiar, and 100% (2/2) among those who were very familiar **(Figure 2G).** Even without prior familiarity, most caregivers reported being open to learning more about gene therapy. A small number of respondents reported reluctance, including 9.5% (2/21) with limited gene therapy familiarity.

### Willingness and comfort with different gene-based treatments

Most caregivers (70.6%, 36/51) indicated they would consider (41.2%, 21/51) or maybe consider (29.4%, 15/51) a gene-based therapy even if it were expected to halt disease progression without reversing existing symptoms **(Figure 3A)**. An additional 13.7% (7/51) reported being unsure, while 15.7% (8/51) indicated they would not consider treatment if it stopped disease progression without symptom reversal. When stratified by caregiver-reported medical complexity, willingness remained present across all medical complexity groups, but response patterns differed. Combined willingness to “still consider” or “maybe consider” was highest in the moderate and significant groups, while caregivers in the mild group expressed greater uncertainty. Responses in the severe group were evenly split but should be interpreted cautiously given the small sample size (n = 4) **(Figure 3B)**.

**Figure 3.**
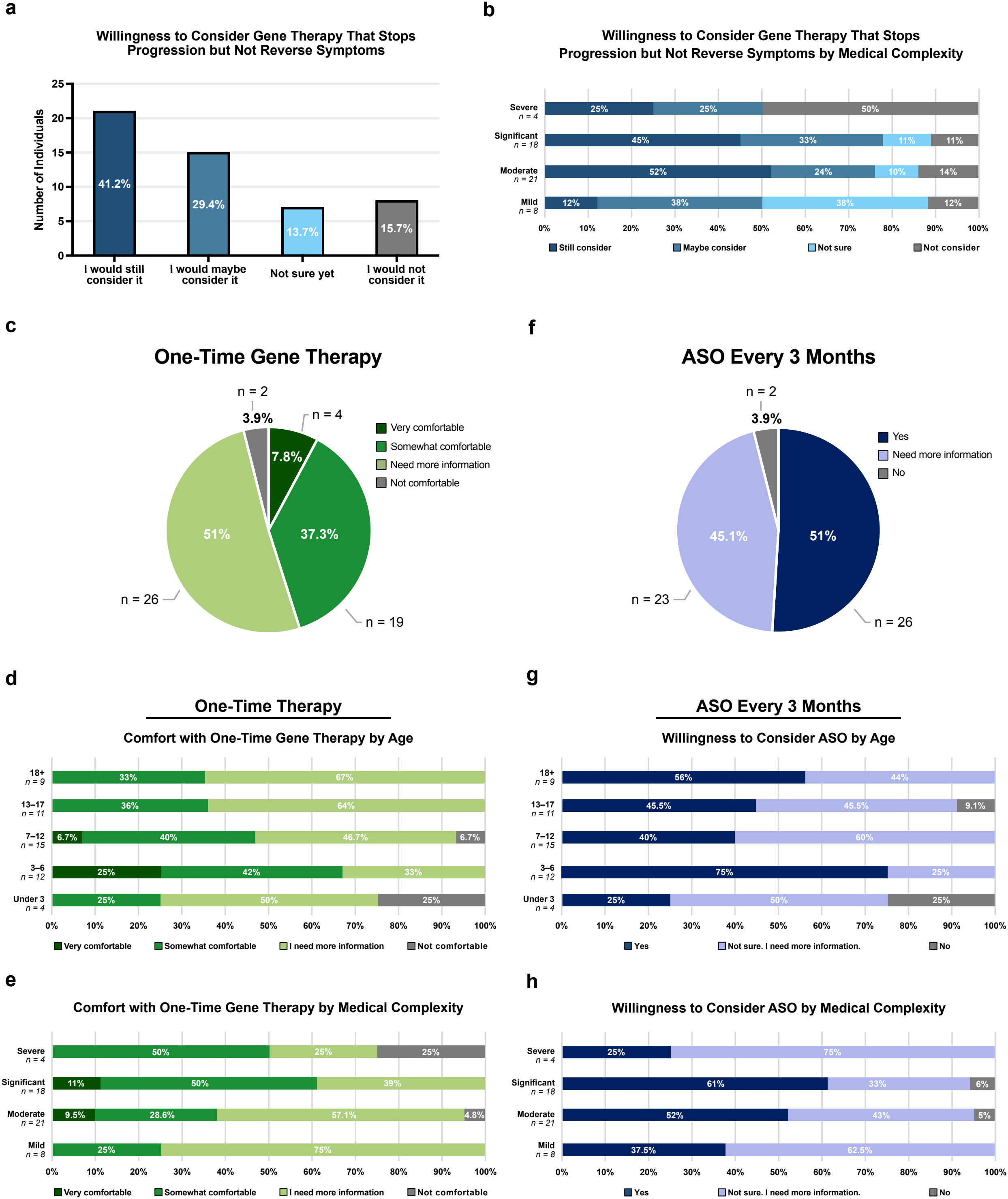
Caregiver willingness and comfort level across gene-based therapy types. **a)** Willingness to consider a gene therapy that halts disease progression without reversing existing symptoms. b) Distribution of caregiver willingness to consider a non-curative therapy across caregiver-reported medical complexity. c) Overall comfort with one-time gene therapy. d) Comfort with a one-time gene therapy by age group. e) Comfort with one-time gene therapy by caregiver-reported medical complexity. f) Willingness to consider an antisense oligonucleotide (ASO) therapy administered every 3 months. g) Willingness to consider ASO therapy stratified by age group. h) Willingness to consider ASO therapy by caregiver-reported medical complexity. Percentages represent the proportion of respondents within each subgroup. Decimals were rounded.

When asked about their comfort level with a one-time gene therapy, 45.1% of caregivers reported being either very comfortable (7.8%, 4/51) or somewhat comfortable (37.3%, 19/51), while 51.0% (26/51) indicated that they needed more information before deciding **(Figure 3C).** Comfort with one-time gene therapy differed across age groups **(Figure 3D)**. Caregivers of children aged 3–6 years reported the highest combined levels of being very or somewhat comfortable, whereas caregivers of adolescents and adults more often indicated that they needed additional information. The need for more information was highest among caregivers of individuals aged 18 years or older (67%, 6/9) and those between the ages of 13–17 (64%, 7/11). Comfort with one-time gene therapy differed by caregiver-reported medical complexity **(Figure 3E)**. Among caregivers of individuals described as mildly affected, 75% (6/8) indicated that they needed more information, and 25% (2/8) reported being somewhat comfortable. By contrast, combined comfort (selecting either “very comfortable” or “somewhat comfortable”) was higher among caregivers of individuals described as moderate (38%, 8/21), significant (61%, 11/18), or severe (50%, 2/4) medical complexity.

Approximately half of caregivers indicated that they would consider an antisense oligonucleotide (ASO) therapy administered every three months (51%, 26/51), while nearly as many reported needing more information before deciding (45.1%, 23/51); only 3.9% (2/51) indicated that they would not consider ASO therapy **(Figure 3F)**. Compared with overall willingness to consider gene therapy, willingness to consider antisense oligonucleotide (ASO) treatment appeared more mixed across age groups. Most age groups showed a split between “yes” and “not sure/I need more information” responses, with the highest willingness observed among caregivers of children aged 3–6 years (75%, 9/12) **(Figure 3G)**. Willingness to consider an ASO administered every three months varied by caregiver-reported medical complexity **(Figure 3H)**. Caregivers of individuals described as significantly or moderately affected most often responded “yes” (61%, 11/18 and 52%, 11/21, respectively). Among caregivers of individuals described as mildly affected, 37.5% (3/8) indicated that they would consider ASO therapy, while 62.5% (5/8) reported needing more information. In the severe group, 25% (1/4) responded “yes” and 75% (3/4) needed more information. Of note, among caregivers of children with reported mild medical complexity, willingness to consider ASO therapy (37.5%, 3/8) **(Figure 3H)** slightly exceeded willingness (i.e., response of “somewhat comfortable”) to consider one-time gene therapy (25%, 2/8) **(Figure 3E).** Comparing responses across the two approaches, caregivers expressed similar overall openness, although the questions used different wording and response options. Approximately half indicated that they would consider an ASO administered every three months (51%, 26/51) **(Figure 3F)**, while 45.1% (23/51) reported being very or somewhat comfortable with a one-time gene therapy **(Figure 3C)**.

Familiarity with gene-based therapies was generally associated with greater openness to both approaches **(Supplementary Figure 1)**. Comfort with one-time gene therapy increased with caregiver-reported familiarity with gene-based therapy **(Supplementary Figure 1A)**. The proportion of caregivers who were very or somewhat comfortable with one-time gene therapy increased from 25% (2/8) among those who were not familiar at all to 42.9% (9/21) among those who had heard of gene-based therapy but did not know much, 50% (10/20) among those who were somewhat familiar, and 100% (2/2) among those who were very familiar. Caregivers with lower familiarity more frequently indicated that they needed more information before deciding. Notably, “not comfortable” responses were reported only among caregivers who had “heard of gene-based therapy but did not know much” (9.5%, 2/21). A similar trend was observed for ASO therapies, where familiarity scaled with willingness to consider the intervention **(Supplementary Figure 1B).** Among caregivers who were unfamiliar with gene therapy, all reported needing additional information before considering ASO treatment.

### Acceptability of gene-therapy delivery methods and broader concerns

Acceptability of gene therapy delivery methods was assessed using a multiple-selection format question and varied by route, with less invasive approaches generally reported as more acceptable **(Figure 4A)**. Intravenous (IV) administration was the most frequently selected acceptable delivery method (70.6%, 36/51), followed by spinal injection (43.1%, 22/51) and injection at the base of the brain (31.4%, 16/51). Surgical delivery through the skull was selected by 7 caregivers (13.7%). Over one-third of caregivers indicated that they needed more information before deciding (39.2%, 20/51), although this response could be selected alongside specific delivery options. Few caregivers reported that none of the delivery methods were acceptable (5.9%, 3/51).

**Figure 4.**
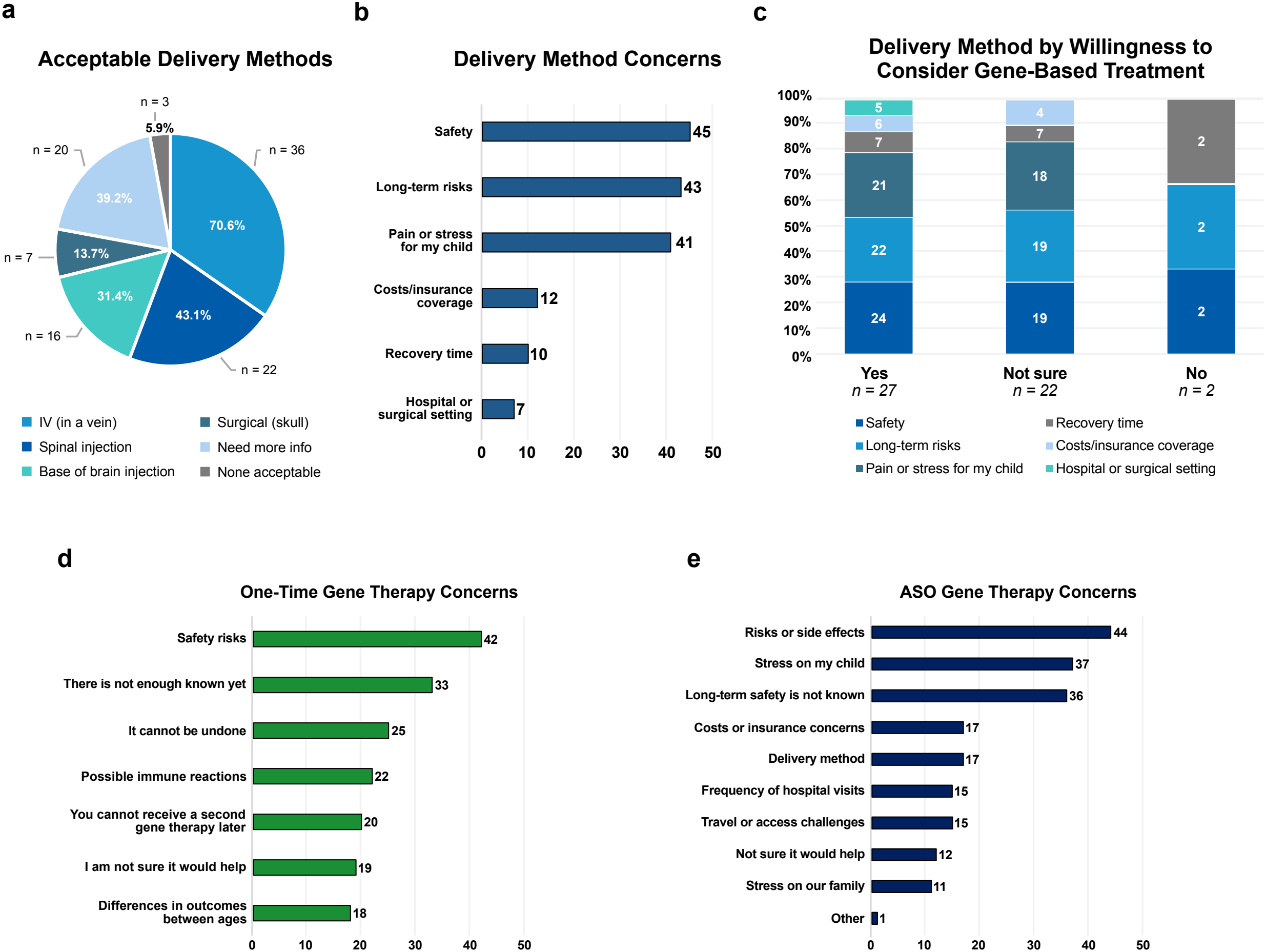
Gene-based therapy delivery method preferences and treatment risk concerns. a) Caregiver-reported preferences for acceptable delivery methods for gene-based therapies, including intravenous (IV), spinal injection, base-of-brain injection, and surgical skull-based delivery. Respondents could select multiple options, so total percentages exceed 100%. b) Reported concerns for delivery method of gene-based therapy. c) Delivery method concerns across levels of willingness to consider gene-based therapies. d) Reported concerns for one-time gene therapy. e) Reported concerns for ASO therapy. Bars indicate the number of respondents that selected each response.

The most frequently reported delivery method concerns related to well-being of the child, including safety (88%, 45/51), long-term risks (84%, 43/51), and pain or stress for the child (80%, 41/51). Logistical challenges were reported less frequently, including costs/insurance coverage (24%, 12/51), recovery time (20%, 10/51), and hospital or surgical setting (14%, 7/51) **(Figure 4B)**. Delivery-related concerns showed no clear relationship with willingness to consider gene-based therapies **(Figure 4C).** For concerns related to a one-time gene therapy, the most frequently selected was safety (82%, 42/51), followed by need for additional research (65%, 33/51), and irreversibility of the treatment (49%, 25/51) **(Figure 4D)**. Caregivers also reported concerns about being unable to receive a second gene therapy later (39%, 20/51) and differences in outcomes between ages (35%, 18/51) **(Figure 4D)**. For ASO therapy, caregiver-reported concerns were related to risks or side effects (86%, 44/51), stress on the child (73%, 37/51), and long-term safety (71%, 36/51) **(Figure 4E)**.

### Clinical trial readiness

Most survey respondents reported that their family had not previously participated in a clinical trial (74.5%, 38/51), while 15.7% (8/51) reported prior participation, and 9.8% (5/51) were unsure **(Figure 5A)**. Most caregivers also reported that travel for a clinical trial would be either very possible (27.5%, 14/51) or possible with support (56.9%, 29/51) **(Figure 5B)**. A smaller proportion reported being unsure about travel feasibility (5.9%, 3/51), or indicated that travel would be difficult (9.8%, 5/51). Nearly half of caregivers reported that financial or logistical support, including travel, lodging, and/or childcare, would help their family participate in a clinical trial (43.1%, 22/51), while 41.2% (21/51) indicated that support might help, and 15.7% (8/51) reported that support would not change participation **(Figure 5C)**.

**Figure 5.**
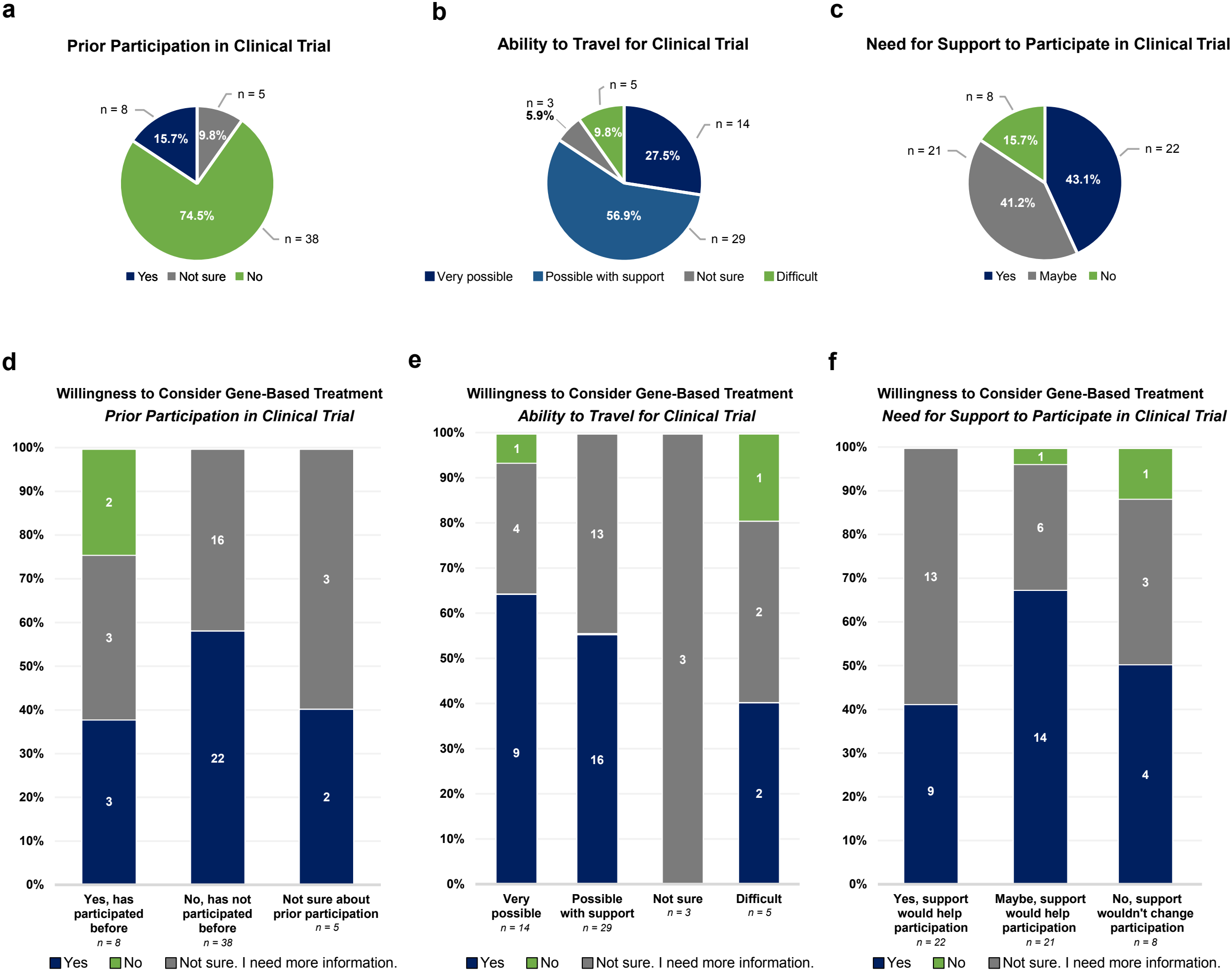
Clinical trial participation readiness and support needs. a) Percentages of prior participation in clinical trials. b) Ability of caregivers to travel to participate in a clinical trial. c) Representation of support needs (travel, lodging, childcare) for clinical trial participation. d) Willingness to consider gene-based therapies by prior participation in clinical trials. e) Willingness to consider gene-based therapies by ability to travel for clinical trials. f) Willingness to consider gene-based therapies by support needs (travel, lodging, childcare) needed for clinical trial participation. Percentages represent the proportion of respondents within each subgroup. Decimals were rounded.

When responses were stratified by prior clinical trial participation, caregivers with prior trial experience indicated willingness to consider gene-based therapy less frequently (37.5%, 3/8) compared to caregivers without prior clinical trial participation (57.9%, 22/38) **(Figure 5D)**; given the small size of the prior trial experience subgroup, this descriptive difference should be interpreted cautiously. Caregivers with prior trial experience were the only group to report unwillingness to consider gene-based therapy (25%, 2/8). Among caregivers who had not previously participated in a clinical trial, 42.1% (16/38) indicated that they needed more information.

Willingness to consider gene therapy also differed based on travel feasibility **(Figure 5E)**. Caregivers who reported that travel would be very possible had the highest proportion of “yes” responses (64%, 9/14), followed by those who reported that travel would be possible with support (55%, 16/29). Among caregivers who indicated that travel would be difficult, responses were more mixed, with 40% (2/5) selecting “yes,” 40% (2/5) selecting “not sure/need more information,” and 20% (1/5) selecting “no.” In contrast, perceived need for financial or logistical support did not show a clear pattern with willingness to consider gene-based therapy, with “yes” responses ranging from 41% to 67% across support-response groups **(Figure 5F)**.

### General gene-therapy sentiment and learning priorities

When asked about their sentiment toward gene-based therapy, about half of caregivers (49%, 25/51) indicated that they were open to learning more **(Figure 6A)**. A smaller proportion reported being “excited and hopeful” (23.5%, 12/51) or “cautious but curious” (23.5%, 12/51), while a few reported feeling unsure or overwhelmed (2%, 1/51) or uninterested (2%, 1/51). The top learning priorities for caregivers included safety (86%, 44/51), expected benefits (82%, 42/51), differences between treatment options (63%, 32/51), and how clinical trials work (59%, 30/51) **(Figure 6B)**. Over half sought information about how children with NDDs are supported during procedures (57%, 29/51). Fewer respondents prioritized clinical trial eligibility (39%, 20/51) and perspectives of other families in the OCNDS community (18%, 9/51). One respondent expressed interest in opportunities for discussions with research teams.

**Figure 6.**
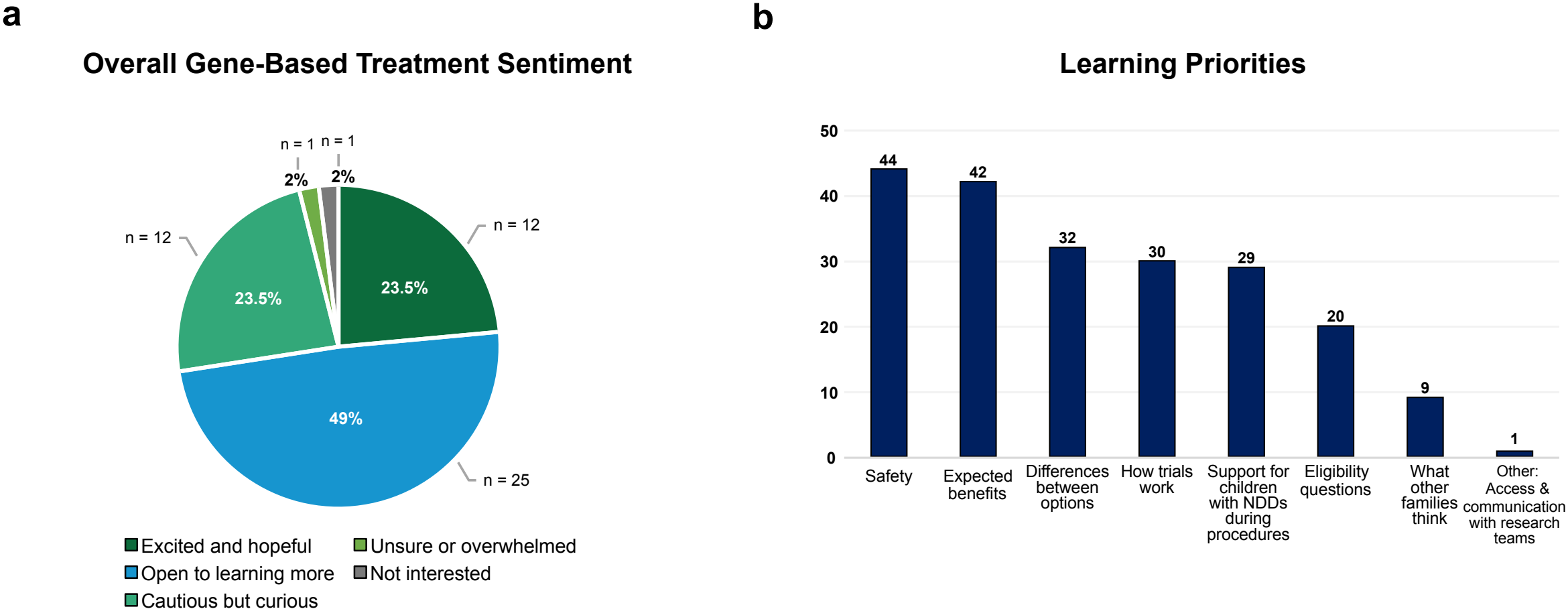
Caregiver perspectives on gene-based therapies and learning topics. a) Perspectives on gene-based therapies, including excitement/hopefulness, openness to learn more, cautious curiosity, uncertainty/overwhelm, and lack of interest. b) Highest priority topics for additional education, including safety, expected benefits, clinical trial logistics, differences between gene-based treatment types, support for children with NDDs during clinical trial procedures, clinical trial eligibility, perspectives from other families, and other (access to research about the therapy and ability to communicate with the clinical trial research team). Bars represent the number of individuals that selected each learning priority.

Open-text responses reinforced these quantitative findings and highlighted the conditional nature of caregiver openness to gene-based therapies. Several caregivers described these approaches as promising or expressed curiosity about their future role, while also emphasizing the need for clearer information before making decisions. Themes raised included safety and potential risks, expected benefits and degree of meaningful change, immune-related concerns, affordability and access, evidence from prior testing, and the current stage and anticipated timeline of treatment development. One caregiver also questioned whether treatment could alter valued aspects of their child’s personality, underscoring that decision-making may involve considerations of identity and quality of life in addition to clinical benefit. Another respondent noted that receiving information in their own language would support greater understanding and more meaningful participation, highlighting the importance of multilingual education and engagement materials. Overall, the responses suggested that families are hopeful and engaged but want transparent, accessible, evidence-based, and realistic information before considering gene-based treatment options.

## DISCUSSION

Most treatments for rare NDDs, including OCNDS, remain focused on symptom management rather than disease modification.^2,8^ As gene-based therapeutic approaches advance toward the clinic for these conditions, their success will depend not only on biological feasibility but on whether affected families understand, accept, and can practically access them. In OCNDS, affected individuals are mostly children, and many, including affected adults with intellectual disability, rely on caregivers or legal guardians for decisions about trial enrollment and consent. Therefore, their perspectives represent not a proxy for patient preference but the actual hub of participation decisions. As a result, characterizing their perspectives early is necessary to assess trial readiness. This study provides insight into caregiver perspectives on gene-based therapies within the OCNDS community. Overall, caregivers demonstrated conditional openness to gene-based therapies, with 96% willing (53%) or unsure and needing more information (43%) and only 4% opposed **(Figure 2D)**. This suggests that many families are receptive to future therapeutic development, while also needing additional information to make informed decisions. Across survey domains, caregiver decision-making appeared to be shaped primarily by familiarity, perceived safety, treatment burden, reversibility, delivery approach, and practical trial feasibility.

### Familiarity with gene therapy as a driver of willingness

Willingness to consider gene-based therapy increased with self-reported familiarity **(Figure 2G)**, and caregivers who were very familiar (n = 2) with gene-based therapy reported the highest comfort with one-time gene therapy and ASO treatments **(Supplementary Figure 1A, 1B)**. Conversely, caregivers with lower familiarity more often indicated that they needed additional information before deciding. These findings suggest that educational readiness may be a modifiable component of therapeutic readiness. Because these data are cross-sectional, we cannot determine whether greater familiarity increases willingness or whether more willing caregivers are more likely to seek out information about gene-based therapies. A pre- and post-evaluation of Foundation-led education (see Future Directions) would help establish the direction of this relationship and whether familiarity is modifiable in a way that affects readiness.

Importantly, lower familiarity did not appear to translate into broad rejection. Instead, many caregivers selected responses indicating uncertainty or a need for more information **(Figure 2, Supplementary Figure 1)**, highlighting an opportunity for proactive, accessible education before clinical trial recruitment begins. Prior work has emphasized the importance of incorporating family and caregiver perspectives into the development of emerging gene therapies.^23^ In the OCNDS community, our findings suggest that this engagement should include practical, decision-enabling education focused on safety, expected benefit, differences between treatment modalities, trial logistics, and procedural support for children with NDDs **(Figure 6B)**.

### Risk-benefit considerations vary by child age and medical complexity

Responses varied by caregiver-reported age and medical complexity, suggesting that perceived risk-benefit considerations may differ across family contexts **(Figure 3)**. Caregivers of younger children more often reported comfort with one-time gene therapy, whereas caregivers of older individuals more frequently indicated that they needed additional information **(Figure 3D)**. Similarly, caregivers of individuals described as mildly affected were more likely to express uncertainty and less likely to report comfort or definitive willingness than caregivers of individuals with moderate, significant, or severe medical complexity **(Figure 3E**, **3H)**. These patterns may reflect differences in perceived urgency, expected benefit, procedural tolerance, or concern about exposing a mildly affected individual to an irreversible intervention. For caregivers of older individuals, uncertainty may also relate to questions about whether intervention later in development would provide meaningful benefit, particularly if existing symptoms are unlikely to be reversed. Caregiver uncertainty around age-dependent benefit is consistent with broader therapeutic development questions in NDDs, where the timing of intervention may influence expected benefit and the symptoms most likely to improve.^24^

The timing of intervention is an important consideration for gene-based therapies in NDDs. Preclinical studies in NDD models suggest that intervention timing may influence therapeutic response, with some phenotypes showing greater rescue when treatment is delivered during earlier developmental periods. For example, Ube3a expression in an Angelman syndrome mouse model identified distinct developmental windows, with early restoration required to rescue several behavioral and epilepsy-related phenotypes, although some synaptic phenotypes remained reversible later in life.^25^ This concept is not limited to gene-based approaches; for example, studies of mTOR inhibition in tuberous sclerosis complex models have also shown that treatment effects can depend on developmental timing and the outcome being measured.^26^ Clinical studies in neuronopathic mucopolysaccharidoses provide related precedent, with younger patients in some gene therapy studies showing greater apparent benefit than those treated later.^27^ However, emerging Rett syndrome gene therapy programs highlight that the therapeutic windows may differ by disorder and intervention: TSHA-102 demonstrated preclinical efficacy in a Rett syndrome model,^28^ and ongoing clinical studies include pediatric, adolescent, and young adult participants, including a pivotal study enrolling females aged 6 to <22 years.^29^ Together, these data support caregiver concerns about age-dependent benefit while underscoring the need to clearly communicate what is known, and unknown, about therapeutic timing in future OCNDS studies.

### Caregiver perspectives on stabilization without symptom reversal

Caregiver willingness to consider a one-time gene therapy that could halt progression without reversing existing symptoms **(Figure 3A**, **3B)** has important implications for endpoint selection and supports the feasibility of progression-based primary endpoints, which are often necessary in early-phase trials for NDDs. In rare NDDs, early-phase trials may not be able to demonstrate broad functional gains over short follow-up periods, and stabilization or prevention of further impairment may be a more realistic therapeutic goal. The finding that most respondents would still consider or might consider such an approach suggests that stabilization-focused endpoints may be broadly acceptable, provided the expected benefits and limitations are communicated clearly. This finding is directly responsive to a question regulators have raised. In December 2024, the FDA Center for Biologics Evaluation and Research (CBER) convened a public listening meeting and opened a docket to understand how patients and caregivers weigh enrollment in gene therapy trials at pre-symptomatic or early-symptomatic stages, where the realistic therapeutic goal may be to prevent or slow progression rather than to reverse established disease.^30^ Our data provide community-level evidence on precisely this question: a majority of OCNDS caregivers indicated openness to a therapy framed around halting progression **(Figure 3A)**, even in the absence of reversal of existing symptoms. This suggests that, for OCNDS and potentially other early-onset NDDs, a stabilization-oriented endpoint strategy may align with both regulatory thinking and caregiver priorities.^30^

### Modality preferences

Age-related response patterns were broadly similar across the two modalities, with the greatest openness observed among caregivers of children aged 3–6 years and greater uncertainty in several other age groups **(Figure 3D**, **3G)**. Differences should be interpreted cautiously because the questions used different wording and response scales. Responses to ASO therapy willingness were descriptively somewhat more favorable than comfort ratings for a one-time gene therapy. This may reflect differing caregiver assumptions about treatment burden, reversibility, and long-term commitment. ASOs are typically administered repeatedly and may be perceived as more adjustable or reversible than one-time gene therapy; however, the survey did not assess caregiver understanding of these modality differences, so the basis for these response patterns cannot be determined. Among caregivers of individuals described as mildly affected, willingness to consider ASO therapy **(Figure 3H)** slightly exceeded willingness to consider one-time gene therapy **(Figure 3E)**, a pattern that may warrant further exploration of whether perceived adjustability matters more when disease burden is viewed as lower, though the small number of respondents in this subgroup limits interpretation.

### Delivery methods

A major challenge for gene-based therapies targeting NDDs is delivery to the central nervous system (CNS), including the need to overcome or bypass the blood-brain barrier.^31^ Approaches range from less invasive intravenous administration, which depends on a vector capable of crossing the blood-brain barrier, to direct intraparenchymal delivery. This distinction is not hypothetical given that the recently approved AAV therapy for aromatic L-amino acid decarboxylase (AADC) deficiency is administered by bilateral intraputaminal infusion under stereotactic guidance, demonstrating that direct CNS delivery is already clinically deployed in a pediatric population.^15^ On the other hand, novel AAV capsids are currently in development to enable widespread brain transduction with intravenous administration.^32^ Caregiver perspectives on delivery route therefore bear directly on near-term trial design and consent rather than on a hypothetical future. In our cohort, acceptability generally declined as delivery methods became more invasive, while complete rejection of all delivery options remained rare ( 5.9%) **(Figure 4A)**. Intravenous administration was the most frequently selected acceptable route, followed by spinal injection, and injection at the base of the brain, whereas surgical delivery through the skull was selected less frequently.

The frequent co-selection of “need more information” (39.2%, n=20) alongside acceptable options suggests that caregivers may not be opposed to invasive delivery methods, but require clearer information about procedural rationale, risks, pain management, recovery, and expected benefit. Since many caregivers identified pain, stress, and child burden as major concerns **(Figure 4B)**, future trial protocols should explicitly describe procedural supports, anesthesia or sedation plans, procedural monitoring, recovery expectations, and accommodations for children with OCNDS. Across multiple survey domains, findings consistently highlighted safety, uncertainty, and child burden as dominant decision drivers. Gene therapy-specific concerns revealed a context-dependent understanding of therapeutic constraints, including irreversibility, one-time dosing limitations, inability to receive subsequent therapies, and uncertainty regarding long-term outcomes **(Figure 4D)**. These concerns have direct implications for consent design; materials for future trials should explicitly address what is known, what is uncertain, what cannot be reversed, and how participation could affect eligibility for future therapeutic trials.

### Clinical trial readiness, education, and implications for trial design

While this study focused on OCNDS, the findings may be relevant to other ultra-rare NDDs approaching therapeutic development. In small patient populations, trial feasibility depends not only on biological rationale and regulatory strategy, but also on whether families understand the intervention, view the procedures as acceptable, and have the practical support needed to participate. Systematically collecting caregiver perspectives before trial launch may help identify modifiable barriers, improve consent materials, and align early-phase trial design with family priorities.

Willingness to consider gene-based therapy does not guarantee participation, which may ultimately depend on practical feasibility. Most caregivers reported that travel would be possible or possible with support, and nearly half indicated that financial or logistical support would help their family participate **(Figure 5B, 5C)**. These findings suggest that clinical trial readiness is not only a matter of therapeutic interest, but also of infrastructure. For ultra-rare disorders, where eligible participants may be geographically dispersed, trial design should proactively account for travel support, lodging, childcare, flexible scheduling, caregiver navigation, and remote or hybrid follow-up when scientifically appropriate.^33,34^ The finding that prior trial experience was associated with both lower willingness and some unwillingness to consider gene-based therapy may reflect the influence of lived research experience on caregiver expectations. While caregivers without prior trial participation may hold a more optimistic view of gene-based therapies, those with prior experience have first-hand experience of some of the burdens that may be associated with clinical research, such as time commitment, uncertainty about outcomes, or experience with adverse effects. This familiarity may reduce enthusiasm but could increase trust in the research process, potentially explaining the heterogeneity of responses in this small subgroup **(Figure 5D)**.

Although caregivers were generally open to gene-based therapies, variable familiarity and limited prior clinical trial experience highlight an important readiness gap. Families prioritized practical, decision-enabling information over technical details, including safety, expected benefits, differences between treatment options, how clinical trials work, and how children would be supported during procedures **(Figure 6B)**. This suggests that education should be designed not simply to explain the science, but to support real-world decision-making. Educational materials should clearly distinguish between therapeutic modalities, describe what participation would involve, explain realistic benefits and limitations, and directly address caregiver concerns about safety, irreversibility, child stress, and future treatment eligibility. From a clinical outcome assessment perspective, caregiver acceptance of stabilization-only benefit supports further exploration of endpoints that reflect preservation of current abilities, continued skill acquisition, or meaningful improvement in targeted functional domains. These may include adaptive behavior trajectories, caregiver-reported functional change, or other measures aligned with daily functioning and family priorities. However, additional work is needed to define what stabilization means in OCNDS, determine which functional domains are most meaningful to families, and assess whether available instruments are sensitive enough to detect changes in this population.

### Limitations and Future Directions

This study has several limitations. Participation was voluntary and may reflect self-selection bias, as caregivers who are more engaged with the Foundation or more interested in therapeutic development may have been more likely to respond. In addition, recruitment through Foundation-associated outreach channels may have introduced ascertainment bias, as families connected to advocacy networks may differ from the broader OCNDS population in familiarity with research, access to information, clinical trial interest, or perceived disease burden. Responses were caregiver-reported and may be influenced by individual experiences, baseline familiarity with gene-based therapies, expectations about future treatments, and interpretation of survey terminology. Another limitation relates to survey distribution and response verification. Since the survey link was distributed through both direct Foundation communications and publicly accessible social media channels, individuals outside the intended OCNDS caregiver population could access the survey, and eligibility could not be independently confirmed for all respondents. Foundation staff identified responses that could not be reasonably linked to the OCNDS community or that raised concerns about possible duplicate or ineligible participation. These responses were excluded before the final analysis. This highlights the importance of using more controlled survey-distribution procedures in future studies. Future Foundation-led surveys will prioritize direct distribution to registered families through email and private, moderated community groups rather than publicly accessible links.

Additional limitations relate to how caregiver-reported characteristics were asked and reported. Medical complexity was assessed using caregiver-selected categorical descriptors without standardized clinical definitions, which may introduce variability in how respondents interpreted categories such as “mild,” “significant,” and “severe.” These categories should therefore be interpreted as perceived burden rather than validated severity classifications. Caregiver-reported perceptions may also be influenced by adaptation over time, consistent with response shift, in which the internal standards and expectations of families managing chronic conditions evolve and influence how disease severity, burden, and treatment risk are perceived.^35^ Subgroup analyses should be interpreted cautiously because several age and severity categories included small numbers of respondents. The survey was descriptive and not designed to test statistical associations or causal relationships. Finally, because some items used broad terms such as “gene therapy,” “gene-based therapy,” or “ASO,” respondents may have differed in their understanding of these approaches. As the survey did not directly measure comprehension, we cannot fully distinguish informed preferences from those based on differing assumptions about each modality.

This survey did not assess responses by *CSNK2A1* variant type. Given the clinical heterogeneity of OCNDS,^3,6,36,37^ future studies could examine whether caregiver perspectives differ by variant or variant class, particularly as genotype-phenotype relationships are further characterized. Future research could also assess caregiver perspectives before and after educational initiatives about gene therapy to determine whether patient advocacy group-led education improves understanding, comfort, or decision readiness. Notably, this survey did not ask caregivers which symptoms or functional domains they would most want a gene-based therapy to address. Identifying these priorities is a critical next step, as it would directly inform endpoint selection and the development of clinical outcome assessments meaningful to families. Despite these limitations, the sample size is notable for an ultra-rare disorder, and the repeated emergence of safety, uncertainty, child burden, and information needs across survey domains suggests that these are central considerations for OCNDS caregivers.

## CONCLUSIONS

Caregivers of individuals with OCNDS expressed conditional openness to gene-based treatments, with responses shaped by safety concerns, uncertainty, expected benefit, and potential burden to the child. Uncertainty and requests for additional information were more common than outright rejection, suggesting that proactive, accessible, and modality-specific education will be important before future clinical trial opportunities arise. Caregivers also demonstrated openness to stabilization as a meaningful therapeutic outcome, even when reversal of existing symptoms was not expected. Although perspectives varied by age, perceived medical complexity, familiarity, and prior clinical trial experience, these subgroup findings were descriptive and should be interpreted cautiously. Overall, the findings provide early caregiver-informed evidence to support the development of consent materials, educational resources, communication strategies, and trial outcomes that reflect the priorities and concerns of the OCNDS community. Similar approaches may be useful for other ultra-rare NDDs approaching therapeutic development.

## Acknowledgements

The authors thank Subha Karumuthil-Melethil, PhD, of Aurelix Bio for reviewing the manuscript and providing helpful comments. We are deeply grateful to the individuals with OCNDS and their families who generously shared their time and perspectives by participating in this survey. We also thank the broader OCNDS community for their ongoing engagement and commitment to advancing research. Editing assistance, including refinement of language, grammar, and figure color choices, was provided by a large language model tool (ChatGPT).

## STATEMENTS AND DECLARATIONS

### Ethics approval and consent to participate

This study was reviewed by Salus IRB and determined on May 15, 2026, to be exempt from the need for IRB review under 45 CFR 46.104(d)(4) (Common Rule Category 4; Salus Number 26361). The study involved secondary analysis of pre-existing caregiver survey data. No new participant recruitment, interaction, or data collection occurred as part of this analysis. Survey participation was voluntary, and informed consent was obtained through voluntary completion and submission of the online survey. Results were analyzed and reported in aggregate, de-identified form.

### Consent for publication

Not applicable. This study reports only aggregate, de-identified survey data.

### Author Contributions

**C.B.**: Data Curation; Formal Analysis; Investigation; Resources; Validation; Visualization; Writing – Review & Editing.

**B.C.**: Investigation; Resources; Data Curation; Project Administration.

**J.S.**: Conceptualization; Methodology; Data Curation; Funding Acquisition.

**B.M.H.**: Investigation; Writing – Review & Editing.

**G.V.R.**: Conceptualization; Methodology; Formal Analysis; Investigation; Data Curation; Visualization; Supervision; Writing – Original Draft; Writing – Review & Editing.

All authors read and approved the final manuscript.

### Data availability

The individual-level data supporting this study are not publicly available and will not be shared. Because OCNDS is an ultra-rare disorder, even de-identified responses could allow participants to be re-identified with a sample size this small.

---

**Supplementary Figure 1.**
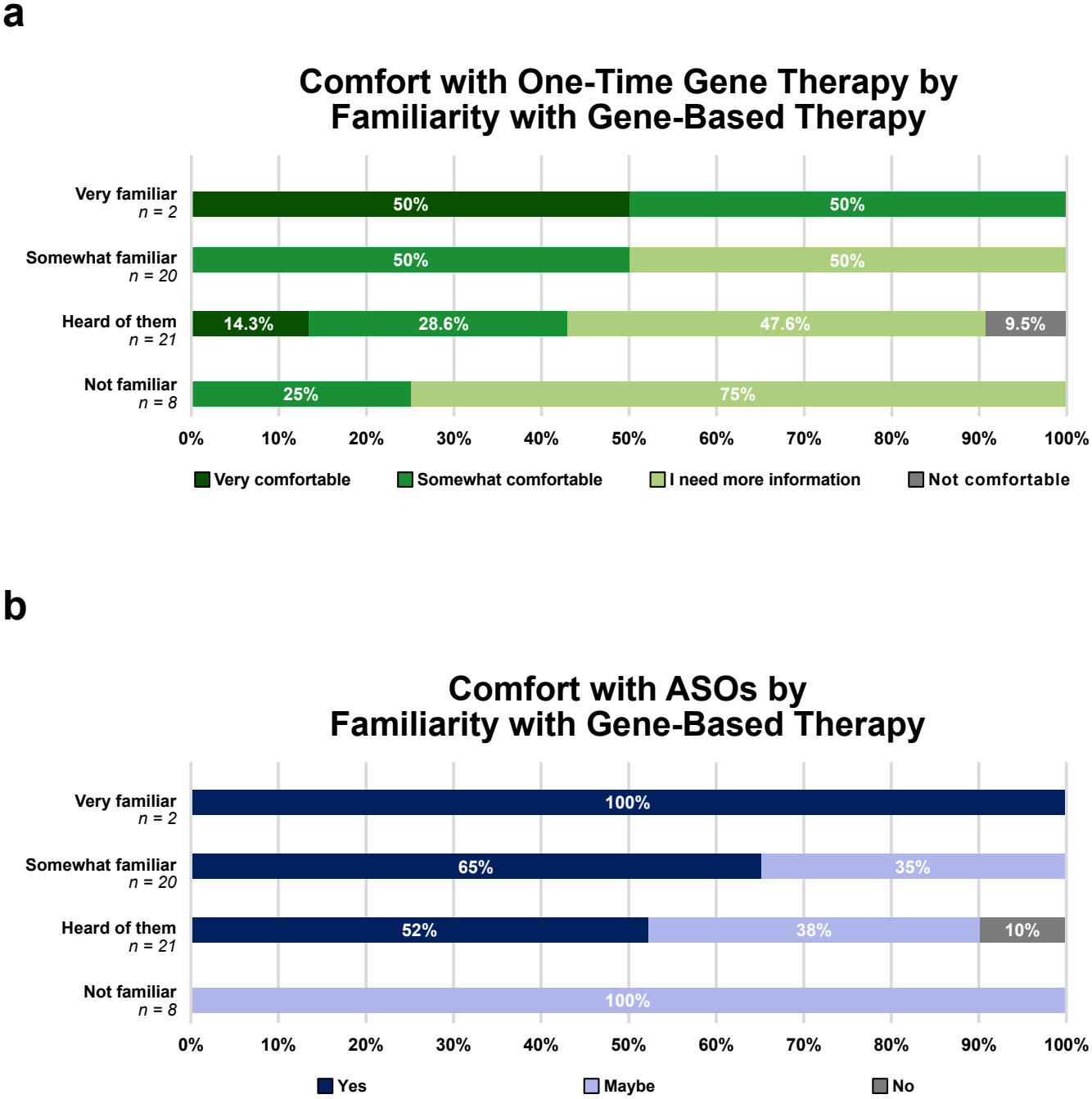
Relationship between familiarity with gene-based therapies and comfort with different therapeutic approaches. a) Comfort with one-time gene therapy by familiarity with gene-based therapies. b) Willingness to consider ASO therapy administered every 3 months by familiarity with gene-based therapies. Percentages represent the proportion of respondents within each familiarity category. Decimals were rounded.

**Supplementary Table 1.** OCNDS Caregiver Gene Therapy Interest and Tolerance Survey Instrument. Survey instrument used to assess caregiver perspectives on gene-based therapies in OCNDS. The table presents the survey sections, item wording, response format, response options, and relevant notes from the Google Forms instrument. The survey was administered in English, with translated reference versions available to support respondents. Open-text responses could be provided in the respondent’s native language. Abbreviations: ASO, antisense oligonucleotide; OCNDS, Okur-Chung Neurodevelopmental Syndrome.

| **Section** | **Item no.** | **Survey item / content** | **Response format** | **Response options / description** | **Notes** |
|---|---|---|---|---|---|
| Introduction / Purpose |  | Purpose statement | Information text | Explained that the Foundation was beginning to explore whether gene-based treatments could help the OCNDS community in the future and that responses would guide future studies, explanations, and resources. | Introductory text |
| Introduction / Purpose |  | What is “gene therapy” in simple terms? | Information text | Plain-language explanation: gene therapy is a treatment that helps a gene do its job. It may add something the body is missing or support the existing gene. Some types are given many times, and some are given once. | Introductory text |
| Introduction / Purpose |  | Community context and translations | Information text | Stated that no treatments were being offered, community perspectives were being gathered, a science snapshot and video were available, and translated versions were provided for reference in multiple OCNDS community languages. | Introductory text |
| About You and Your Child | 1 | How old is your child with OCNDS? | Single choice | Under 3; 3-6; 7-12; 13-17; 18+ | Required |
| About You and Your Child | 2 | How would you describe your child’s current medical complexity? | Single choice | Mild; Moderate; Significant; Severe; Not sure | Required |
| About You and Your Child | 3 | Has your child participated in a clinical study or trial before? | Single choice | Yes; No; Not sure | Required |
| General Comfort Level | 4 | How familiar are you with gene-based treatments in general? | Single choice | Very familiar; Somewhat familiar; Heard of them but do not know much; Not familiar at all | Required |
| General Comfort Level | 5 | Would you consider a gene-based treatment for your child? | Single choice | Yes; No; Not sure. I need more information. | Required |
| General Comfort Level | 6 | If you answered “No” or “Not sure,” what is the main reason? | Multiple selection | I need more information; I am worried about safety; I am not comfortable with treatments involving genes; I do not want my child in an early-stage treatment; I do not think a gene-based approach would help my child; Past experiences make me hesitant; Other | Prompted for respondents answering No or Not sure |
| Delivery Methods | 7 | If a gene-based therapy required one of the following delivery methods, which would feel acceptable? | Multiple selection | IV (in a vein); Spinal injection (like an epidural); Injection at the base of the brain; A surgery that temporarily removes a small piece of skull to place medicine into a ventricle; None of these feel acceptable; I need more information before deciding | Required |
| Delivery Methods | 8 | For the methods that concern you, what feels most important to understand? Select your top 3. | Multiple selection, top 3 | Safety; Pain or stress for my child; Recovery time; Hospital or surgical setting; Long-term risks; Costs/insurance coverage; Other | Required |
| ASO-Type Treatments (repeat dosing) |  | ASO-type treatment description | Information text | ASOs were described as short molecules that help the gene send better messages and do not change DNA. The description noted that they would likely be given in a hospital several times a year, possibly for many years. | Plain-language description before ASO items |
| ASO-Type Treatments (repeat dosing) | 9 | Would you consider an ASO treatment that requires dosing every 3 months? | Single choice | Yes; No; Maybe. I need more information. | Required |
| ASO-Type Treatments (repeat dosing) | 10 | What concerns you most? | Multiple selection | Frequency of hospital visits; Risks or side effects; Stress on my child; Stress on our family; Travel or access challenges; Long-term safety is not known; Delivery method; Not sure it would help; Cost or insurance concerns; Other | Required |
| One-Time Gene Therapy (AAV-type or similar) |  | One-time gene therapy description | Information text | A one-time treatment was described as giving a working copy of the gene. The description stated that it cannot be repeated later and that a person usually cannot receive another gene therapy again after receiving one. | Plain-language description before one-time gene therapy items |
| One-Time Gene Therapy (AAV-type or similar) | 11 | How comfortable are you with a one-time gene therapy? | Single choice | Very comfortable; Somewhat comfortable; Not comfortable; I need more information | Required |
| One-Time Gene Therapy (AAV-type or similar) | 12 | What concerns you most? | Multiple selection | Safety risks; It cannot be undone; You cannot receive a second gene therapy later; There is not enough known yet; I am not sure it would help; Differences in outcomes between ages; Possible immune reactions; Other | Required |
| One-Time Gene Therapy (AAV-type or similar) | 13 | If a one-time therapy had the potential to stop progression but not reverse symptoms, how would you feel? | Single choice | I would still consider it; I would maybe consider it; I would not consider it; Not sure yet | Required |
| Trial Readiness and Practical Considerations | 14 | If a future clinical trial required regular travel to a major hospital or research center, how possible would that be for your family? | Single choice | Very possible; Possible with support; Difficult; Not possible; Not sure | Required |
| Trial Readiness and Practical Considerations | 15 | Would financial or logistical support (travel, lodging, childcare) change your ability to participate? | Single choice | Yes; Maybe; No; Not sure | Required |
| Trial Readiness and Practical Considerations | 16 | Other comments related to participating in clinical trials? | Open text | Free-text response | Optional |
| Overall Feelings | 17 | Which statement best describes how you feel right now about gene-based treatments for OCNDS? | Single choice | I am open to learning more; I am excited and hopeful; I am cautious but curious; I am unsure or overwhelmed; I am uncomfortable with the idea; I am not interested; Other | Required |
| Overall Feelings | 18 | What would you most like help understanding next? | Multiple selection | Safety; Expected benefits; Differences between options; What other families think; How trials work; How children with neurodevelopmental disorders are supported during procedures; Eligibility questions; Other | Required |
| Optional Comments | 19 | Is there anything else you want us to know about how you are thinking about gene-based treatments at this stage? | Open text | Free-text response | Optional |

